# A Longitudinal Analysis: Rising Creatinine Levels and Alzheimer’s Disease and its Biomarkers

**DOI:** 10.64898/2026.12.24.26371394

**Authors:** Vrinda Kalia, Hanisha Udhani, Saurabh Dubey, Renu Nandakumar, Dolly Reyes, Jennifer J. Manly, Adam M. Brickman, Yian Gu, Lawrence S. Honig, Richard Mayeux, Gary W. Miller, Badri Vardarajan

**Author notes:** Address Correspondence to: Badri N. Vardarajan, PhD, Taub Institute, Columbia University, 620 West 168th Street, New York, NY 10032, Gary W. Miller, PhD, Dept of Environmental Health Sciences, Columbia University, 722 West 168th Street, New York, NY 10032, Richard Mayeux, MD, MSc, Neurological Institute, Columbia University, 710 W 168th St, New York, NY 10032.

## Abstract

**Importance:** Impaired kidney function has been linked both to increased AD biomarkers, as well as to increased risk of AD, but studies exploring the relationship between creatinine levels over time and AD biomarkers have been limited.

**Objective:** To determine the relationship of kidney function with AD diagnosis and AD blood biomarker concentrations.

**Design:** We analyzed longitudinal plasma samples acquired at three time points from individuals between 1994 and 2021, in the Washington Heights, Hamilton Heights, and Inwood Columbia Aging Project.

**Setting:** Community-based prospective cohort study.

**Participants:** The group comprised non-Hispanic White (23.2%), non-Hispanic Black (23.8%), and Caribbean Hispanic (53%) individuals. Women accounted for 68.2% of the participants.

**Exposures:** Creatinine levels were measured in plasma samples using high-resolution mass spectrometry and metabolite identity was confirmed using a chemical standard. A latent class mixed model was used to identify two longitudinal trajectories: stable creatinine (SC) and increasing creatinine (IC).

**Main Outcome(s) and Measure(s):** AD diagnoses based on a biomarker-based cut-off (BM+AD): plasma P-tau181 ≥ 2.63 pg/mL, irrespective of clinical symptoms. Alzheimer’s disease related biomarker concentrations: Ptau181, NfL, GFAP, Aβ_42_/Aβ_40_ and their trajectories.

**Results:** Among 617 participants (mean age of 80 [6.65] years at third time point), there were 304 individuals designated as BM+AD (49.3%, defined as biomarker positive with or without clinical symptoms), and 44 individuals diagnosed with other dementia (7.1%, defined as presence of clinical symptoms without biomarker positivity) by the third time point. Plasma creatinine was associated with an increased risk of both diagnoses. It was also positively associated with: P-tau181 levels in BM+AD and other dementia groups, NfL in BM+AD and controls, GFAP in BM+AD and other dementia, and it was negatively associated with Aβ_42_/Aβ_40_ among those with BM+AD. There were no differences in sex, ethnic group, age, *APOE-ε4* alleles, or follow up time between participants in the SC (N = 321, 52%) and IC (N=296, 48%) groups. The IC group had higher levels of P-tau181 (OR, 1.25, 95% CI,1.04 – 1.50) and NfL (OR, 1.47, 95% CI,1.19 – 1.81) and a 35% higher risk of BM+AD (AHR, 1.35, 95% CI, 1.03 – 1.76). The IC group also had higher levels of uremic toxins, including indoxyl sulfate, kynurenine, uric acid and asymmetric dimethylarginine. There was no significant difference in GFAP or Aβ_42_/Aβ_40_ between the two groups nor was there a difference in the incidence rate of other dementia (AHR, 0.76, 95% CI, 0.42 – 1.39).

**Conclusion and Relevance:** As creatinine levels increased there was an increase in AD biomarker levels, and classification of the sample based on longitudinal creatinine trajectories showed a greater risk of a diagnosis of BM+AD among those with increasing creatinine.

**Key points:** 

**Question:** What is the relationship between increasing creatinine levels and biomarkers of Alzheimer’s disease (AD)?

**Findings:** In this longitudinal cohort study of older adults living in Northern Manhattan, 296 participants with increasing levels of creatinine over time had a higher burden of AD biomarkers P-tau181 and NfL, and they were at a higher risk of biomarker-positive (BM+) AD compared to 321 participants with a stable creatinine levels.

**Meaning:** Individuals with increasing plasma creatinine levels have increases in AD biomarkers levels and likelihood of BM+AD. Creatinine level changes may be an important variable to consider in AD biomarker studies.

## 1. Introduction

Alzheimer’s disease (AD) is the leading cause of dementia, which is projected to affect 152.8 million people worldwide by 2050^1^. Blood-based biomarkers of AD including plasma levels of P-tau181, P-tau217, and of neurodegeneration, including neurofilament light chain (NfL) and glial fibrillary protein (GFAP) have shown high sensitivity and specificity for identifying people with AD^2–5^. Studies have reported high negative predictive power and lower positive predictive values for autopsy-confirmed AD, and AD with elevated levels of P-tau181 and P-tau217^2–4^. This suggests that factors other than AD pathology such as impaired kidney function may affect plasma biomarker levels in some individuals.

Impaired kidney function and AD both frequent in elderly and co-occur^6,7^ and an interplay between the kidneys and the brain has been identified^8^. Chronic kidney disease affects approximately 700 million people worldwide^9^ and is characterized by persistent abnormalities in kidney structure or function^10^. Kidney disease and clinical diagnosis of AD have similar risk factors, including lifestyle factors, diet, and hypertension^11^. Vascular mechanisms may play an important role in the kidney-brain axis^12^. Several studies have reported an association between impaired kidney function and blood AD biomarker levels^13–15^ but studies investigating the link between kidney function and risk of dementia or AD have shown mixed results^13,16–19^.

In this study, we examined the longitudinal association of plasma creatinine (a marker of kidney function) with plasma AD biomarkers (P-tau181, Aβ_42_/Aβ_40_, NfL, GFAP) and incident diagnosis of biomarker positive AD (BM+AD) determined based on a plasma P-tau181 cut-off^3^. We had complete longitudinal data for P-tau181 available in all participants and a subset with P-tau217 levels measured. Through sensitivity analysis, we validated the P-tau181 findings using P-tau217 data. We used longitudinal metabolomics data to identify two subpopulations with different trajectories of creatinine, one reflecting stable kidney function and another with declining kidney function and considered the burden of AD biomarkers and risk of BM+AD in the two groups. To explore the possible mechanisms underlying the increased risk of AD among those with declining kidney function, we investigated the differences in circulating metabolites, endophenotypes of AD as measured by MRI, and medication history in the two subgroups.

## 2. Methods

### 2.1. The Washington Heights, Hamilton Heights, and Inwood Columbia Aging Project (WHICAP)

Participants have been enrolled from the Washington Heights, Hamilton Heights and Inwood neighborhoods in Northern Manhattan for over two decades in this community aging study. The cohort comprises non-Hispanic whites (24%), African Americans (28%), Caribbean Hispanics (48%) mostly from the Dominican Republic and Puerto Rico, and 68% of the participants are women. During each assessment, participants receive a neuropsychological test battery, medical interview and are re-consented for sharing of genetic information and autopsy. Blood is drawn, bar-coded, and brought to the laboratory within two hours of collection. All the medical, neurological, psychiatric, and neuropsychological data collected are reviewed at a weekly consensus conference. Clinical diagnosis of AD is based on accepted criteria^20^.

### 2.2. Biomarkers and AD classification

The methods have been previously described in detail^3,21^. Briefly, biomarker assessments were carried out utilizing the Quanterix Simoa single molecule array technology HD-X platform. Samples were diluted and assayed in duplicate following package insert protocols using four Quanterix kits: Neurology 3-Plex A for Aβ_42_ and Aβ_40_; P-tau181 v2 Advantage for tau phosphorylated at threonine 181 (P-tau181); ALZpath Simoa P-tau217 v2 for P-tau217; and Neurology 2-Plex B for NfL and GFAP. Biomarker levels were log_10_-transformed and auto scaled before statistical analysis. More information can be found in supplementary materials. A previous analysis in a cohort of people with Caribbean Hispanic ancestry^3^ found that plasma P-tau181 and P-tau181/Aβ_42_ ratio were the most discriminatory biomarkers between patients with AD and healthy controls. Using established laboratory CSF biomarker cut points, they used plasma biomarkers data available in the same individuals with CSF biomarkers to determine the classification performance and optimal cut points for each plasma biomarker. In the same cohort, we found strong positive correlation between plasma P-tau181 and P-tau217 levels and saw similar directions of associations between plasma metabolites and the two P-tau isoforms^22^.

For our analysis, participants with plasma biomarker positivity (P-tau181 ≥ 2.63 pg/mL) were considered to have BM+AD, irrespective of clinical diagnosis. Participants with a clinical diagnosis of dementia but without plasma biomarker positivity were considered to have “other dementia”.

### 2.3. Metabolomics data

The metabolomics data generation has been previously described^21^. Briefly, plasma metabolites were extracted using acetonitrile fortified with internal standards and the extracts were injected in triplicate on two chromatographic columns: a hydrophilic interaction column (HILIC) under positive ionization (HILIC+) and a C18 column under negative ionization (C18-) coupled to a Thermo Orbitrap HFX Q-Exactive mass spectrometer, scanning for molecules within 85 – 1250 Da, the methodological details have been previously published^23,24^. The non-targeted mass spectral data were processed through a computational pipeline that leverages open-source feature detection and peak alignment software, apLCMS^25^ and xMSanalyzer^26^. The feature tables contained information on the mass-to-charge (m/z) ratio, retention time, and median summarized abundance/intensity of each ion for each sample. Each of these ions are referred to as metabolic features. Adjustment for batch effects was performed using ComBat ^27^. For the analysis, metabolic features detected in at least 70% of all the samples were retained, leaving 2,788 features from the HILIC+ column and 2,953 features from the C18- column. Zero-intensity values were considered below the detection limit of the instrument and were imputed with half the minimum intensity observed for each metabolic feature. The intensity of each metabolic feature was log_2_ transformed and auto scaled for normalization and standardization.

Principal component analysis identified 11 individuals as outliers that were excluded from the analysis (Supplementary Figure S1). Metabolic feature annotations were performed in two stages. First, the features were matched to the internal reference library with curated chemical standards. Second, the features were matched against the human metabolome database using the xMSannotator package^28^. The confidence in annotation was based on criteria defined by Schymanski et al^29^, where level 1 has the highest confidence and level 5 the least. Of the 2,788 features retained for analysis from the HILIC+ column, 1,797 (64%) were annotated, 104 at level 1 confidence (5.7 % of annotated), 781 at level 3 confidence (43% of annotated), and 912 at level 5 (50% of annotated). Of the 2,953 features retained from the C18- column, 1,851 (63%) were annotated, 132 at level 1 (7.1% of annotated), 955 at level 3 (52% of annotated), and 764 at level 5 confidence (41% of annotated). Metabolite class membership was determined using RefMet^30^. For biochemical pathway level interpretation of results, we used the mummichog (v2) algorithm^31^, analyzed using the MetaboAnalystR package^32^ with 1,000 permutations and p-value cut-off of 0.01.

### 2.4. Creatinine measurement

The identity of metabolic features from both columns annotated as creatinine was confirmed using a chemical standard. In a subset of samples (n = 256), serum creatinine, measured by standard clinical methodology using the Jaffe reaction method^33^, was strongly correlated with plasma creatinine intensity (r = 0.64, p < 2.2e-16, Supplementary Figure S2). Based on the correlations, the feature annotated as creatinine from the HILIC+ column that matched to the chemical standard (Δ ppm = 3.42, retention time difference = 6.2 s) was used for the analysis.

### 2.5. Other phenotypic, clinical, and covariate data

Medication use was recorded in participants that reported any chronic conditions, such as hypertension, heart disease, etc. MRI measurements to assess vascular and cerebrovascular phenotypes including white matter hyperintensity, brain infarcts, and presence of microbleeds have been previously described^34^. We used scans that were within three years of the blood draw that was used to measure plasma AD biomarkers and metabolite profiles.

Collection of autopsy data in the cohort has also been described^35^. Age at diagnosis (for cases) or last visit (controls), sex (male/female), and ethnic group (non-Hispanic White/ Black/ Caribbean Hispanic) were included as covariates in all models.

### 2.6. Data analysis

All statistical analyses were conducted in R (version 4.4.1). The version numbers for packages used for analysis can be found in the supplementary materials.

#### 2.6.1. Associations between creatinine and AD and biomarkers

We estimated the association between creatinine and blood biomarker levels using linear mixed effects models with a random intercept for each individual and a random slope for follow up time, implemented using the lme4 package. The models were adjusted for age at baseline, sex, ethnic group, and follow up time in years. We performed this analysis within each diagnosis group (BM+AD or other dementia), controls, and with all samples. We used generalized linear mixed effect models to estimate the association between creatinine levels and BM+AD and other dementia with a random intercept for each subject and without a random slope since that introduced model convergence issues. We also determined the relationship between these outcomes and change in creatinine levels over time for each participant (slope of creatinine), determined using the random effects generated from a linear mixed effects model that regressed the levels of creatinine on age, sex, ethnic group, and follow up time, with a random intercept for each participant and a random slope for follow up time. The relationship between the slope of creatinine and the outcomes at the third timepoint was modeled using linear regression for the blood biomarkers and logistic regression for BM+ AD and other dementia, compared to controls.

#### 2.6.2. Construction of creatinine trajectories

To construct the trajectories of plasma creatinine measured over time, we used latent class mixed models (LCMM), implemented using the lcmm^36^ package. LCMM is an extension of the standard linear mixed model that can handle varying times and number of measurements between subjects. It also defines subgroups of different trajectories using heterogeneity in the data. We looked for different subgroups in the data based on the trajectory of creatinine, after adjustment for age, sex, and ethnic groups. We decided *a priori* to create two trajectory subgroups for ease of statistical comparison, but we also tested the model fit for 3 and 4 subgroups and performed sensitivity analysis using the 3-subgroup model, which had a lower Bayesian information criterion than the two-subgroup model. The subgroups captured two types of trajectories: stable creatinine levels over time and increasing creatinine levels over time. The mean posterior probability of belonging to each group was around 0.51, thus we conducted sensitivity analyses, described in section 2.6.9, by restricting the main analyses to those with posterior probability of classification greater than the value at the 90^th^ percentile.

#### 2.6.3. Biomarker profile of creatinine-derived subgroups

The associations between biomarker levels and creatinine cluster membership were determined used generalized linear mixed effects regression models, adjusted for age at the first visit, sex, ethnic group, and follow-up time. A random intercept was included for each subject and a random slope for follow up time.

#### 2.6.4. Difference in Alzheimer’s disease diagnosis in the creatinine-derived subgroups

Survival analysis was performed to determine the hazard ratio for the diagnosis of BM+AD and other dementia. Participants with diagnosis at the first time point (n = 201 for BM+AD and n = 21 for other dementia) were removed from the analysis for the respective outcomes. A cox proportional hazards model adjusted for age, sex, and ethnic group was used and the results were visualized using the adjustedCurves package.

#### 2.6.5. Metabolic features associated with the creatinine-derived subgroups

To determine the relationship between metabolic features and subgroup membership, we first used generalized linear mixed models (like in section 2.6.3) but observed issues with convergence for more than 50% of the metabolic features. Therefore, we decided instead to implement a marginal model using generalized estimating equations assuming an independent correlation structure using the gee package. The models were adjusted for age at first time point, sex, ethnic group, and follow up time, and grouped by participant. All continuous variables were z-scaled to improve model fit. We used robust standard errors for inference. We also looked at this relationship in individuals with BM+AD and other dementia using data from the last time point modeled using logistic regression adjusting for the same covariates. All results were adjusted for multiple comparisons using the Benjamini-Hochberg method to control the false discovery rate^37^.

#### 2.6.6. MRI cerebrovascular phenotypes in the two subgroups

MRI based cerebrovascular phenotypes were available in a subset of participants (n = 242, 118 in the stable creatinine and 124 in the increasing creatinine subgroups). We determined the relationship between levels of creatinine and subgroup membership with white matter hyperintensity (WMH), presence of microbleeds/silent infarcts, and brain infarcts using linear and logistic regression. All models were adjusted for age, sex, ethnic group, field strength, and the difference in years between the blood draw and MRI scan. The model with WMH was additionally adjusted for intracranial volume.

#### 2.6.7. Medication history in the two subgroups

Medication history was available for all participants. Given the sparse nature of some medication use, we restricted our analysis to 16 medications/ categories taken by at least 10% of the participants (Supplementary table 1). The odds of being on a medication in the increasing creatinine subgroup compared to the stable creatinine subgroup was determined using logistic regression adjusted for age, sex, and ethnic groups, and stratified by time point.

#### 2.6.8. Prediction of autopsy/PET confirmed Alzheimer’s disease

In a subset of individuals (n = 20, 10 in each creatinine trajectory subgroup) autopsy or PET data were available. PET/autopsy confirmed AD diagnosis was used to determine the power of creatinine to predict AD and whether it improved AD prediction over blood AD biomarkers. Using principal component analysis, we created linear combinations of five predictors: P-tau181, NfL, GFAP, Aβ_42_/Aβ_40_ ratio, and creatinine, from the third time point and all predictor levels were centered and scaled. The first three PCs were used for subsequent analysis and accounted for more than 80% of the variance in the data. We determined the power of P-tau181, creatinine, and a combination of PC1, PC2, and PC3, to improve the classification of participants with PET/autopsy confirmed AD over age, sex, and ethnic group (considered the base model) using logistic regression. Receiver operator curve analysis was performed using the pROC package, and the MacFadden R-squared was calculated using the pscl package.

#### 2.6.9. Sensitivity analysis

To determine the robustness of our results, we conducted two sensitivity analyses. The first by restricting analyses to those participants in the 90th percentile of posterior probability of belonging to a subgroup determined from the LCMM analysis (n= 62 in each subgroup). In the second, we used the classifications determined by a three-subgroup model by combining clusters 2 and 3 into one group representing those with increasing creatinine levels (n = 32) and another group with stable creatinine (n = 585) (Supplementary Figure S3). For both sets of data, we performed analyses to determine the difference in biomarker levels between the two subgroups (as described in section 2.6.3) and hazard ratio of BM+AD (as described in section 2.6.4).

## 3. Results

Women accounted for about 68% of the population, about 53% were Caribbean Hispanic, 24% were non-Hispanic Black and 23% were White, and roughly 25% had at least one *APOE-ε4* allele. The mean follow up time was 3.35 years between the first and second time point and 6.73 between the first and third timepoint (Supplementary Table S2). There were 201 people with BM+AD at the first timepoint, 250 (49 incident diagnosis) at the second timepoint, and 304 (54 incident diagnosis) at the third time point.

### 3.1. Creatinine associated with biomarkers and AD

Compared to controls, creatinine was positively associated with BM+AD (β = 0.91, 95% CI, 0.65 – 1.17) and (BM-) other dementia (β = 1.04, 95% CI, 0.09 – 1.98) (Supplementary Table S3A). Among all individuals, creatinine was positively associated with P-tau181 levels (β = 0.18, 95% CI, 0.14 – 0.22), NfL (β = 0.21, 95% CI, 0.17 – 0.25), and GFAP (β = 0.1, 95% CI, 0.05 – 0.14) and negatively associated with Aβ_42_/Aβ_40_ ratio (β = -0.05, 95% CI, -0.09 - -0.002). Among those with BM+AD, creatinine was positively associated with P-tau181, NfL GFAP, and negatively associated with Aβ_42_/Aβ_40_ ratio. Among those with (BM-) other dementia, creatinine was positively associated with P-tau181 and GFAP, while among controls, creatinine was positively associated with only NfL (Figure 1 C). The slope of creatinine was also positively associated with BM+AD (β = 10.8, 95% CI, 5.88 – 15.84) but not with (BM-) other dementia (β = 2.49, 95% CI, -7.19 – 12.19). The slope of creatinine was positively associated with P-tau181 (β = 5.5, 95% CI, 3.78 – 7.28), NfL (β = 5.82, 95% CI, 4.01 – 7.63), and GFAP (β = 2.26, 95% CI, 0.53 – 3.99) but not associated with Aβ_42_/Aβ_40_ ratio (Supplementary Table SB). P-tau217, measured at one time point in 582 people, was strongly correlated with P-tau181 (r = 0.71, p < 2.2e-16) and was positively associated with creatinine (β = 0.38, 95% CI, 0.19 - 0.57), similar to the association between P-tau181 and creatinine (β = 0.35, 95% CI, 0.17 -0.52) analyzed in the same individuals (Supplementary Figure S3).

**Figure 1.**
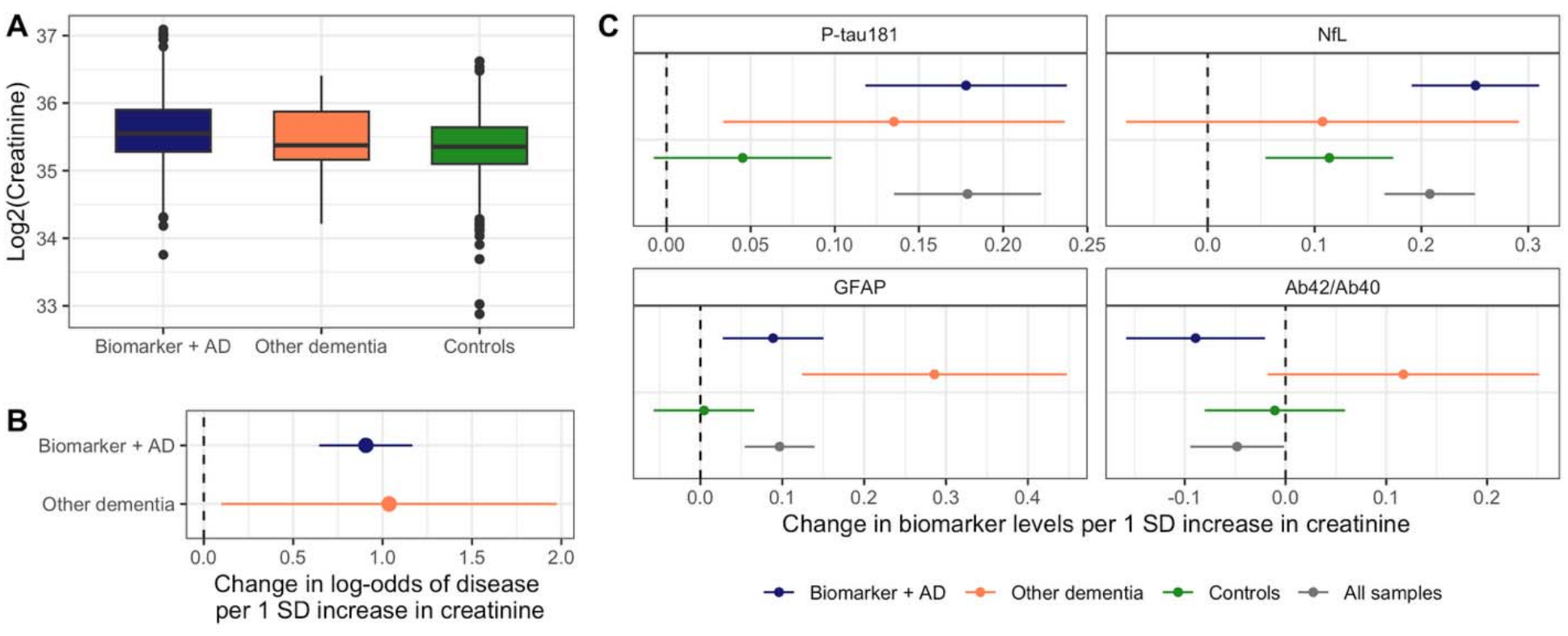
Association between creatinine and AD and plasma biomarkers. Creatinine levels were higher among those with BM+ AD and other dementia (A and B). P-tau181 was positively associated with creatinine among those with BM+ AD and other dementia. NfL was positively associated with creatinine among those with BM+ AD and among controls. GFAP was positively associated with creatinine among those with BM+ AD and other dementia. Aβ_42_/Aβ_40_ was negatively associated with creatinine among those with BM+ AD (C).

### 3.2. Identification of creatinine trajectories and their characteristics

LCMM identified two subgroups, an increasing creatinine (IC) subgroup (n = 296) and a stable creatinine (SC) subgroup (n = 321) (Figure 2). The mean [SD] Log_2_ creatinine intensity was similar across the timepoints for the SC group (35.2 [0.37] at first, 35.2 [0.36] at second, and 35.2 [0.37] at third timepoint) and increased across the timepoints in the IC group (35.6 [0.44] at first, 35.8 [0.39] at second, and 35.9 [0.37] at third timepoint, Table 1). The two subgroups had similar proportions of women, ethnic groups, numbers of *APOE-ε4* alleles, and mean follow up time (Table 1). They were also similar in age and body mass index (BMI) across the three time points. There was no difference in proportion of BM+AD in the two subgroups at the first time point (34% in IC vs 32% in SC), but the IC subgroup had higher a proportion of BM+AD at the second (47% in IC vs 35% in SC) and third (56% in IC vs 43% in SC) timepoint. P-tau181 and NfL were higher among those in the IC subgroup at all three timepoints. The Aβ_42_/Aβ_40_ ratio was significantly lower among those in the IC subgroup at the first time point but there was no significant difference between the two subgroups at the second and third time point while levels of GFAP were significantly higher in the IC subgroup only at the third timepoint (Table 1).

**Figure 2.**
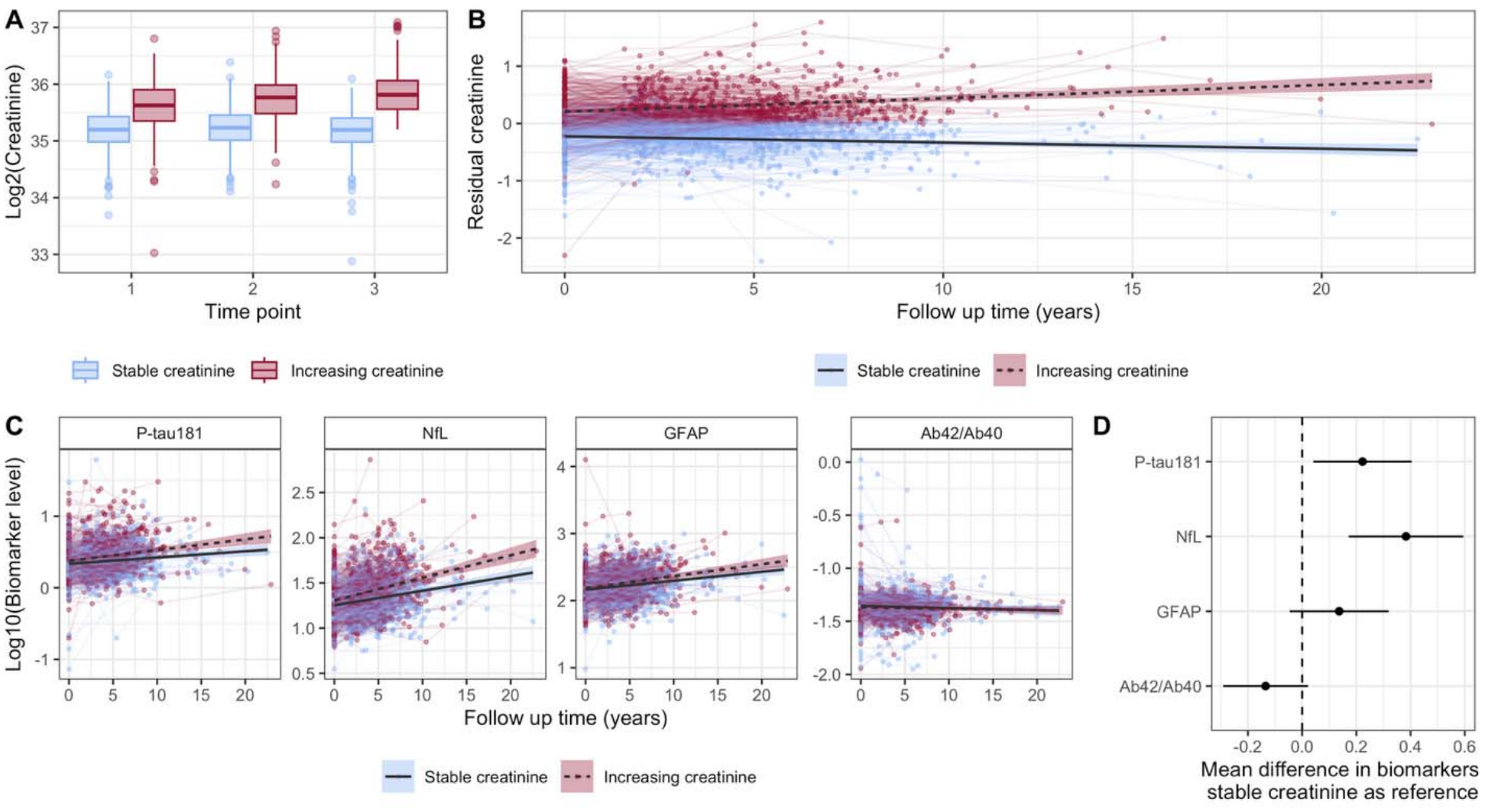
Two subgroups with different creatinine trajectories. Using latent class mixed models, we identified two subgroups with different creatinine trajectories, one with stable levels of creatinine over time (blue) and the other with increasing creatinine over time (red), after adjusting for ethnic group, sex, and age. In A, the box and whisker plots show the median and 25^th^ and 75^th^ quartile of log2 creatinine levels. The median log2 intensity of creatinine at the third time point was higher than at the first time point among those in increasing creatinine subgroup but the levels at the two timepoints were similar among those in the stable creatinine subgroup (A). After adjusting for ethnic group, sex, and age, those in the increasing creatinine subgroup had levels of creatinine that increased over the follow up time while those in the stable creatinine subgroup showed little change in levels over follow up time (B). Visual inspection of biomarker levels in the two subgroups over time suggested differences in levels of P-tau181 and NfL between the two subgroups (C) and the mean levels of P-tau181 and NfL were significantly higher among those in the IC subgroup (D).

**Table 1.** Demographic characteristics and levels of AD biomarkers among participants in the two subgroups.

|  | **Stable creatinine<br>(N = 321)** |  |  |  | **Increasing creatinine<br>(N = 296)** |  |  |  | **P value** |
|---|---|---|---|---|---|---|---|---|---|
| **Sex** |  |  |  |  |  |  |  |  |  |
| Male | 100 (31.2%) |  |  |  | 96 (32.4%) |  |  |  | 0.799 |
| Female | 221 (68.8%) |  |  |  | 200 (67.6%) |  |  |  |  |
| **Ethnic group** |  |  |  |  |  |  |  |  |  |
| White | 74 (23.1%) |  |  |  | 69 (23.3%) |  |  |  | 0.872 |
| Non-Hispanic Black | 74 (23.1%) |  |  |  | 73 (24.7%) |  |  |  |  |
| Caribbean Hispanic | 173 (53.9%) |  |  |  | 154 (52.0%) |  |  |  |  |
| **APOE-ε4 alleles** |  |  |  |  |  |  |  |  |  |
| 0 | 242 (75.4%) |  |  |  | 219 (74.0%) |  |  |  | 0.591 |
| 1 | 73 (22.7%) |  |  |  | 73 (24.7%) |  |  |  |  |
| 2 | 6 (1.9%) |  |  |  | 3 (1.0%) |  |  |  |  |
| Missing | 0 (0%) |  |  |  | 1 (0.3%) |  |  |  |  |
| **Follow up time between 1<sup>st</sup> and 2<sup>nd</sup> timepoint (years)** |  |  |  |  |  |  |  |  |  |
| Mean [SD] | 3.38 (1.99) |  |  |  | 3.32 (1.84) |  |  |  | 0.723 |
| **Follow up time between 1<sup>st</sup> and 3<sup>rd</sup> timepoint (years)** |  |  |  |  |  |  |  |  |  |
| Mean [SD] | 6.84 (2.96) |  |  |  | 6.61 (2.61) |  |  |  | 0.306 |
|  | **Time point 1** |  |  | **Time point 2** |  |  | **Time point 3** |  |  |
|  | **Stable creatinine (N=321)** | **Increasing creatinine (N=296)** | **P value** | **Stable creatinine (N=321)** | **Increasing creatinine (N=296)** | **P value** | **Stable creatinine (N=321)** | **Increasing creatinine (N=296)** | **P value** |
| **Age (years)** |  |  |  |  |  |  |  |  |  |
| Mean [SD] | 73.4 [5.79] | 73.3 [5.49] | 0.851 | 76.7 [6.37] | 76.5 [5.99] | 0.701 | 80.1 [6.94] | 79.8 [6.32] | 0.56 |
| **BMI** |  |  |  |  |  |  |  |  |  |
| Mean [SD] | 27.7 [4.43] | 28.0 [4.44] | 0.408 | 27.6 [4.80] | 27.8 [4.32] | 0.599 | 27.0 [4.43] | 27.8 [4.51] | 0.0742 |
| Missing | 88 (27.4%) | 71 (24.0%) |  | 59 (18.4%) | 74 (25.0%) |  | 73 (22.7%) | 86 (29.1%) |  |
| **Diagnosis** |  |  |  |  |  |  |  |  |  |
| BM+ Alzheimer’s disease | 101 (31.5%) | 100 (33.8%) | 0.146 | 111 (34.6%) | 139 (47.0%) | 0.0066* | 137 (42.7%) | 167 (56.4%) | 0.0017* |
| Other dementia | 7 (2.2%) | 14 (4.7%) |  | 17 (5.3%) | 15 (5.1%) |  | 29 (9.0%) | 15 (5.1%) |  |
| Controls | 213 (66.4%) | 181 (61.1%) |  | 193 (60.1%) | 142 (48.0%) |  | 155 (48.3%) | 114 (38.5%) |  |
| Missing | 0 (0%) | 1 (0.3%) |  |  |  |  |  |  |  |
| **Creatinine (Log<sub>2</sub>(intensity))** |  |  |  |  |  |  |  |  |  |
| Mean [SD] | 35.2 [0.374] | 35.6 [0.436] | <0.001* | 35.2 [0.356] | 35.8 [0.387] | <0.001* | 35.2 [0.374] | 35.9 [0.372] | <0.001* |
| **P-tau181** |  |  |  |  |  |  |  |  |  |
| Mean [SD] | 2.47 [1.97] | 2.82 [2.22] | 0.0432* | 2.77 [3.59] | 3.33 [3.16] | 0.039* | 2.89 [1.79] | 3.66 [3.17] | <0.001* |
| Missing | 0 (0%) | 1 (0.3%) |  |  |  |  |  |  |  |
| **NFL** |  |  |  |  |  |  |  |  |  |
| Mean [SD] | 19.8 [9.65] | 23.6 [15.4] | <0.001* | 22.9 [14.4] | 29.4 [24.3] | <0.001* | 27.5 [18.8] | 38.5 [49.4] | <0.001* |
| **GFAP** |  |  |  |  |  |  |  |  |  |
| Mean [SD] | 163 [82.8] | 216 [735] | 0.223 | 184 [113] | 203 [140] | 0.0751 | 212 [128] | 239 [174] | 0.0329* |
| **Aβ<sub>42</sub>/Aβ<sub>40</sub>** |  |  |  |  |  |  |  |  |  |
| Mean [SD] | 0.0545 [0.0787] | 0.0450 [0.0175] | 0.037* | 0.0462 [0.0421] | 0.0438 [0.0158] | 0.34 | 0.0448 [0.0302] | 0.0428 [0.0161] | 0.312 |
| Missing | 4 (1.2%) | 3 (1.0%) |  | 0 (0%) | 1 (0.3%) |  | 0 (0%) | 1 (0.3%) |  |

### 3.3. Differential biomarker burden in the two subgroups

Individuals in the IC subgroup had 25% higher P-tau181 levels (odds ratio (OR): 1.25, 95% confidence interval (CI): 1.04 – 1.5) and 47% higher NfL levels (OR: 1.47, 95% CI: 1.19 – 1.81) (Figure 2, Supplementary Table S4) compared to those in the SC group. They also had 15% higher GFAP levels, but this was not statistically significant (OR: 1.15, 95% CI: 0.96 – 1.38). The Aβ_42_/Aβ_40_ levels were lower in the IC subgroup but not significantly different between the two groups (OR: 0.87, 95% CI: 0.75 – 1.02).

### 3.4. Greater risk of AD in increasing creatinine trajectory subgroup

The adjusted survival analysis found a 35% increased risk of BM+AD in the IC subgroup compared to the SC subgroup (adjusted hazard ratio (AHR): 1.35, 95% CI, 1.03 – 1.76; Figure 3 A). No significant differences were observed in the risk of (BM-) other dementia (AHR: 0.76, 95% CI, 0.42 – 1.39) between the IC and SC subgroups (Figure 3 B). By the third time point, there was a greater proportion of people with (BM-) other dementia in the SC group (9%) compared to the IC group (5%, Table 1, Figure 3 C). All patients with PET/autopsy confirmed AD in the IC subgroup also had antemortem BM+AD, but 2 (40%) PET/autopsy confirmed patients with stable creatinine did not have antemortem BM+AD (Figure 3 D).

**Figure 3.**
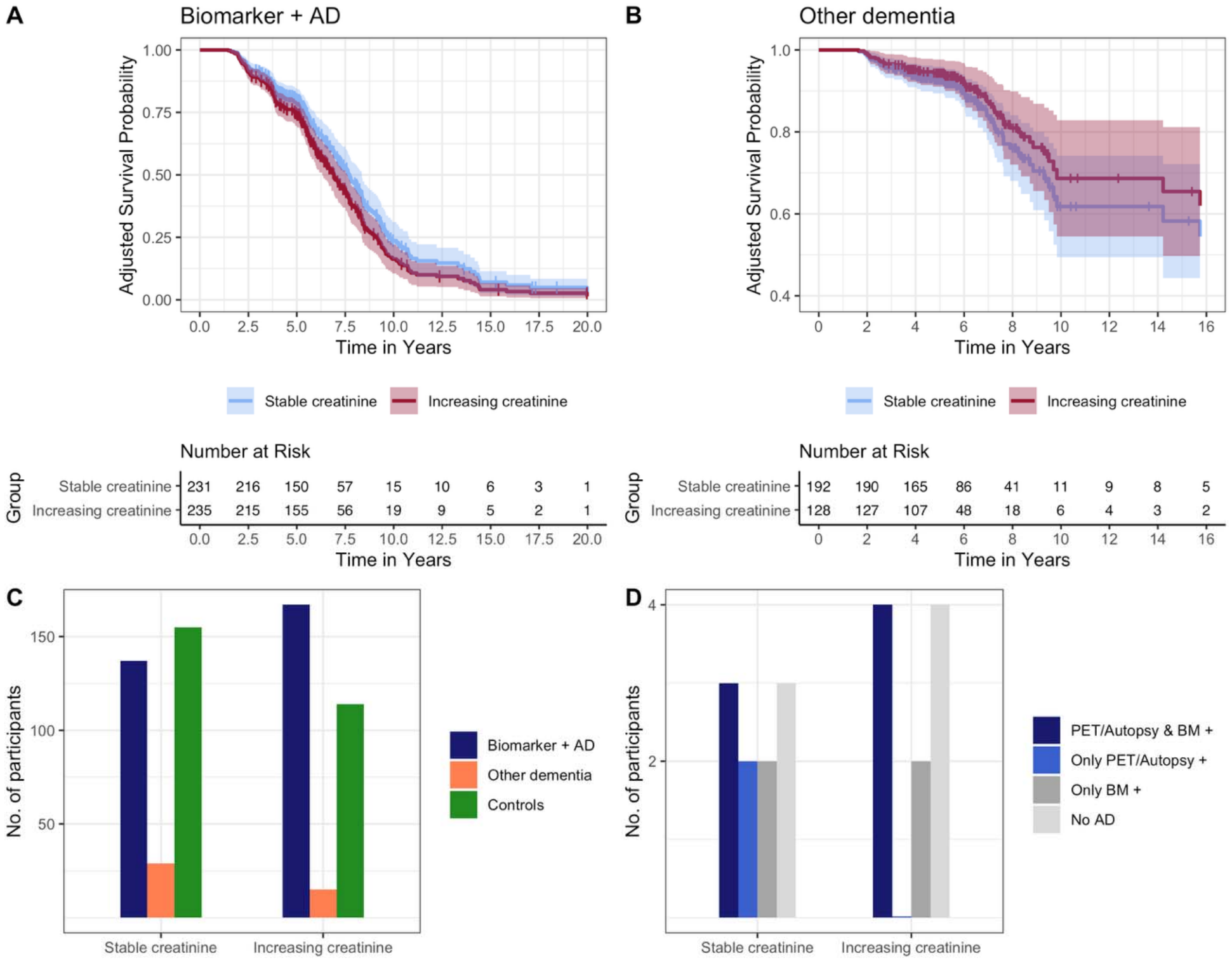
Probability of biomarker + AD and other dementia in the two subgroups. Survival analysis performed with adjustment for age, sex, and ethnic group, estimated no difference in the risk of other dementia (AHR: 0.76, 95% CI, 0.42 – 1.39, B) between the two subgroups but people in increasing creatinine subgroup were at a higher risk of BM+ AD compared to those in the stable creatinine group (AHR: 1.35, 95% CI, 1.03 – 1.76, A). A greater proportion of people in the stable creatinine subgroup had other dementia (9%) compared to those in the increasing creatinine subgroup (5.1%, C) and greater proportion in the increasing creatinine subgroup (56.4%) had BM+ AD compared to those in the stable creatinine subgroup (42.7%). Among a subset of participants with PET/ autopsy data (n = 20), there were 2 participants in the stable creatinine subgroup with PET/ autopsy confirmed AD without biomarker positivity while no participants in the increasing creatinine subgroup had PET/ autopsy confirmed AD without biomarker positivity (D).

### 3.5. Lipids, amino acids, and uremic toxins were associated with increasing creatinine trajectory

After adjusting for multiple comparisons, a total of 409 metabolic features were significantly associated with subgroup membership (Figure 4 A, Supplementary Table S5). Several amino acids were higher in the IC subgroup compared to those with SC (Figure 4 B and D). Those in the IC subgroup also had a higher burden of uremic toxins indoxyl sulfate (OR, 1.39, 95% CI, 1.21 – 1.59, FDR q-value, 2.8E-04), kynurenine (OR, 1.91, 95% CI, 1.50 – 2.43, FDR q-value, 5.1E-06), p-cresol sulfate (OR,1.35 95% CI,1.14 – 1.61, FDR q-value, 0.03), uric acid (OR, 1.85 95% CI, 1.59 – 2.16, FDR q-value, 4.5E-12) and asymmetric dimethylarginine (ADMA) (OR,1.53, 95% CI, 1.33 – 1.76, FDR q-value, 2.E-07) (Figure 4 D, E). Creatine, several lipid metabolites, glycerophospholipids and sphingolipids were lower in the IC subgroup (Figure 4 B). Pathway analysis indicated the significantly different features enriched pathways related to the TCA cycle, vitamin E, urea cycle, alanine and aspartate, and purine metabolism (Figure 4 C).

**Figure 4.**
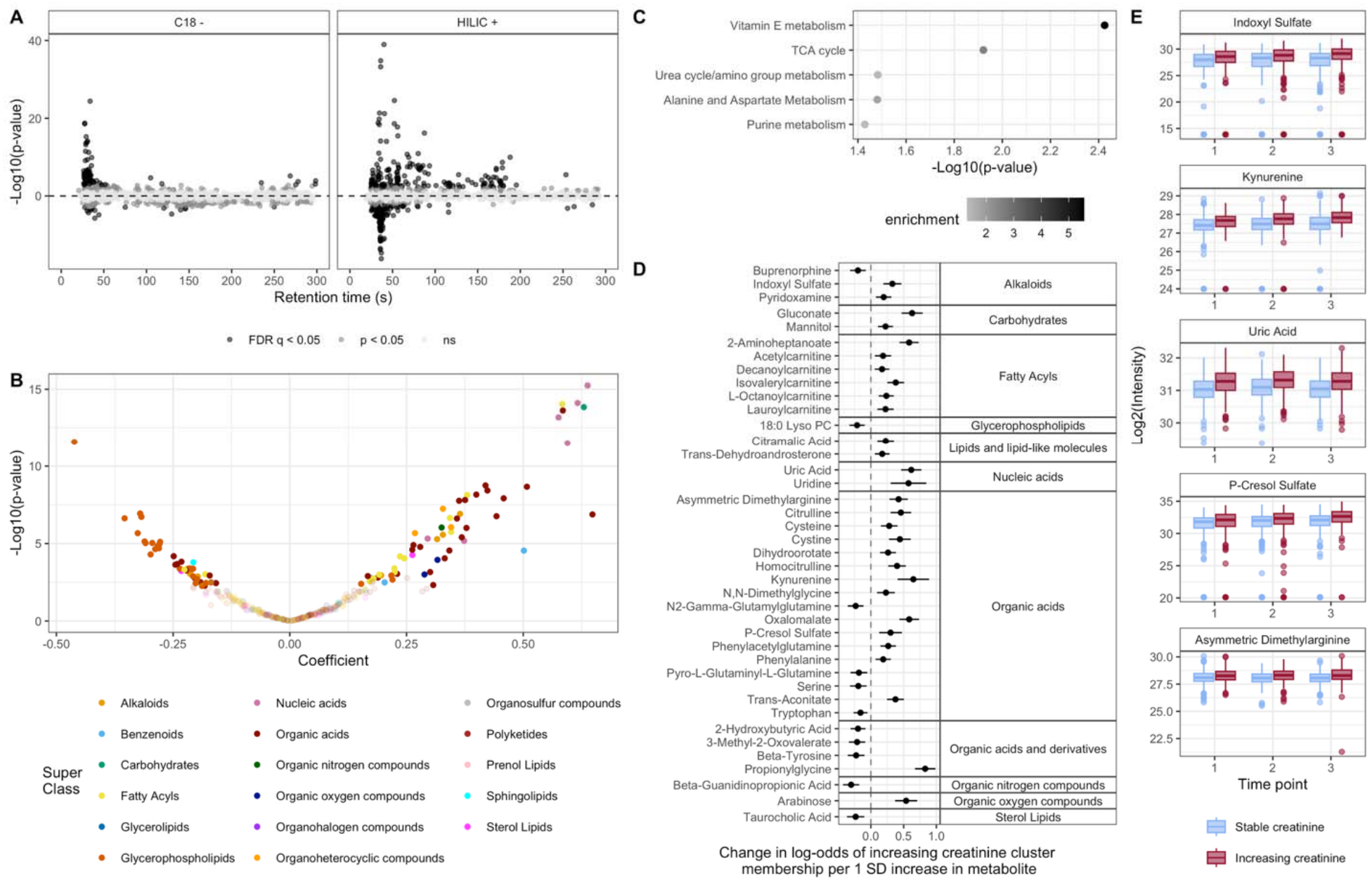
Plasma metabolites associated with increasing creatinine subgroup membership. After adjusting for age at baseline, sex, ethnic group, and follow up time, generalized estimating equations showed several features significantly different between the two subgroups, after adjusting for multiple comparisons (A). Those in the increasing creatinine subgroup had higher levels of amino acids, carbohydrates, and lower levels of glycerophospholipids and sphingolipids (B). Pathway analysis indicated enrichment in pathways related to vitamin E and energy metabolism (C). The metabolites with level 1 annotation confidence significantly different between the two subgroups are shown in D. Levels of several uremic toxins (all measured at level 1 confidence) were found to be higher in the increasing creatinine subgroup (E).

Within individuals with BM+AD, 283 features were significantly associated with subgroup membership (Supplementary Table S6). Similar to the full analysis, some amino acids and lipids were lower among those with IC while uremic toxins uric acid, ADMA and kynurenine were higher in the IC subgroup (Supplementary Table S6). None of the metabolic features were significantly different between the two subgroups within those with (BM-) other dementia (Supplementary Table S7).

### 3.6. Relationship with MRI measurements

The presence of microbleeds was positively associated with levels of creatinine (β = 0.14, 95% CI: 0.007 – 0.266, Supplementary Table S8). Creatinine trajectory subgroup membership was not associated with any of the MRI measurements (Supplementary Figure S4).

### 3.7. Increasing creatinine subgroup more likely to take medications that act on the cardiovascular system

Those in the IC subgroup were more likely to take medications indicated for cardiovascular disease including ACE inhibitors, calcium-channel blocking agents, beta-blockers, and anti-hyperlipidemics. They were also more likely to receive thyroid supplementation and were more likely to take diuretics (Supplementary Figure S5).

### 3.8. Addition of creatinine nominally improved disease prediction

In the subset of people with PET/Autopsy confirmed AD diagnosis (n = 20), the addition of P-tau181 to the base model (age, sex, and ethnic group) improved disease classification (R^2^ = 0.13, area under the curve (AUC): 0.75, 95% CI: 0.52 – 0.97) over the base model (R^2^ = 0.12, AUC: 0.69, 95% CI, 0.44 – 0.94). The addition of creatinine to the base model did not improve the AUC for classification of AD (R^2^ = 0.12, AUC: 0.71, 95% CI, 0.45 – 0.96). Adding the first 3 biomarker derived PCs (comprising of P-tau181, GFAP, NfL, creatinine, and Aβ_42_/Aβ_40_) to the base model improved the classification more than adding P-tau181 alone (R^2^ = 0.18, AUC: 0.77, 95% CI, 0.55 – 0.98; Supplementary Figure S6). Among those in the IC subgroup (n = 10), including P-tau181 improved disease classification a lot more (R^2^ = 0.61, AUC: 0.96, 95% CI, 0.84 – 1.0) than the base model alone (R^2^ = 0.33, AUC: 0.88, 95% CI, 0.65 – 1.0).

### 3.9. Sensitivity analysis

Sensitivity analysis replicated the main results. Among the subset of participants in the top 90^th^ percentile of posterior probability from the two cluster LCMM model, we saw a higher burden of P-tau181, NfL, and GFAP levels in the IC subgroup (Supplementary Table S9A) and a greater risk of BM+AD (AHR: 2.66, 95% CI: 1.36 – 5.21) in the IC subgroup. There was no difference in risk of (BM-) other dementia between the two subgroups (Supplementary Figure S7). Among those classified with SC or IC from the three-subgroup model (Supplementary Figure S8), there was a higher burden of P-tau181 and NfL (Supplementary Table S9B) and a greater risk of AD (AHR: 1.51, 95% CI: 0.89 – 2.55), though not statistically significant, in the increasing creatinine subgroup. There was no difference in the risk of other dementia between the two subgroups (Supplementary Figure S8).

## 4. Discussion

In this longitudinal study of community-dwelling individuals living in Northern Manhattan, New York, with data from BM+AD, (BM-) other dementia, plasma biomarkers, and non-targeted plasma metabolomics data available at three time points, over 6.1 years on average, we observed a statistically significant relationship of creatinine levels with plasma AD biomarkers and the diagnosis of BM+AD. We defined two subgroups with different creatinine trajectories: stable creatinine (SC) and increasing creatinine (IC) levels. The IC subgroup had higher levels of AD biomarkers and were at a higher risk (hazard ratio) for BM+AD than the SC subgroup.

They also had higher levels of several uremic toxins and lower levels of glycerophospholipids, metabolites that were also associated with BM+AD (Figure 5). Those in the IC subgroup were more likely to receive thyroid supplementation and medications that act on the cardiovascular system, providing evidence of prevalent vascular and metabolic dysfunction among those with poor kidney function. Importantly, creatinine levels were associated with presence of cerebral microbleeds, providing evidence of cerebrovascular changes related to poor kidney function. P-tau181 performed better in predicting autopsy/PET confirmed AD among the IC subgroup and all those in the IC subgroup with autopsy/PET confirmed AD also had plasma biomarker positivity. These results highlight the utility of using trends in creatinine levels over time to identify people at a higher risk of developing AD defined by biomarker levels. The results also present evidence of possible mechanisms that may underlie the increased risk of AD, i.e., the higher levels of uremic toxins, cerebrovascular insults, and cardiovascular co-morbidities.

**Figure 5.**
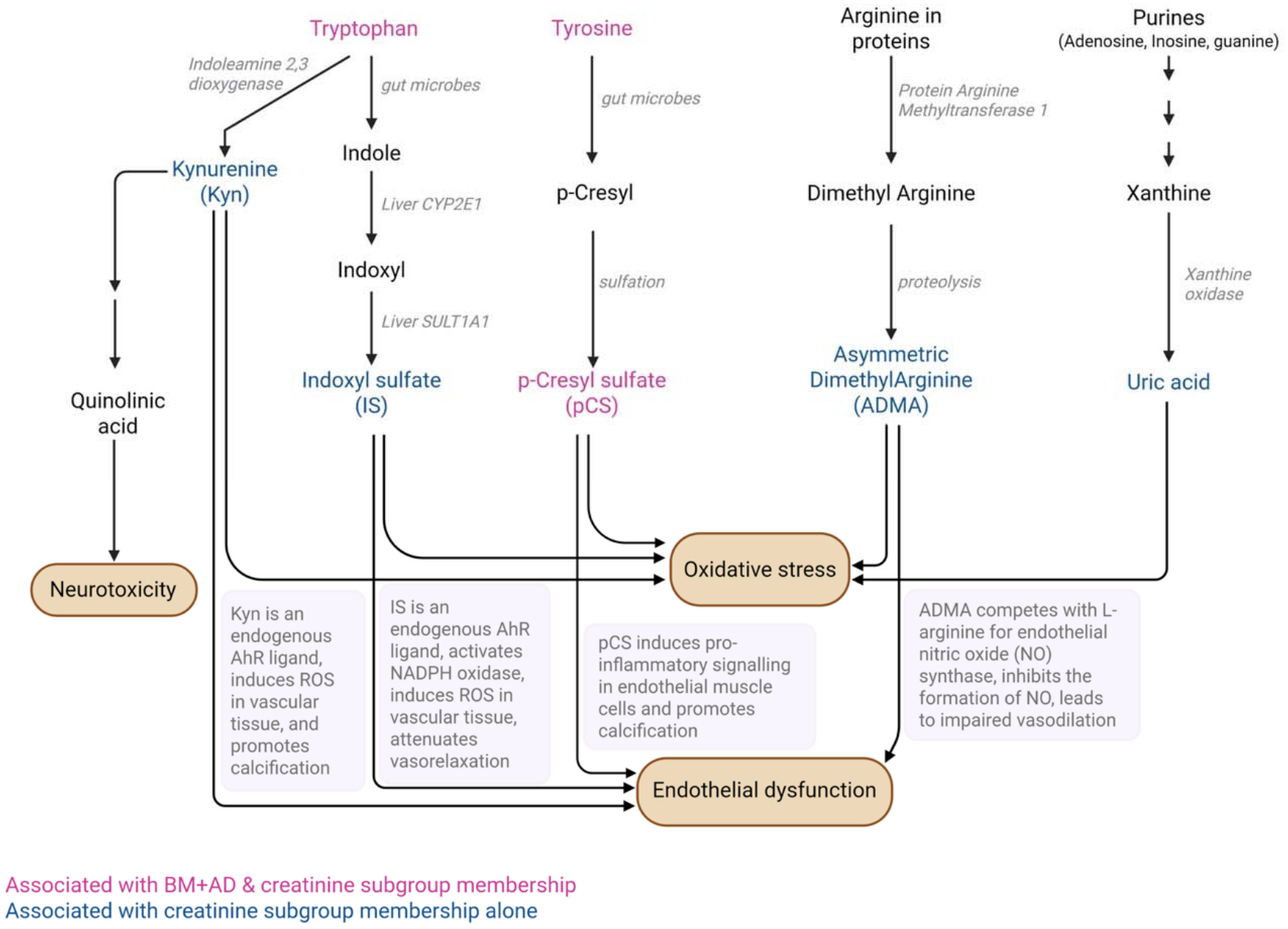
Uremic toxins associated with creatinine trajectory subgroup membership induce oxidative stress and endothelial dysfunction. Uremic toxins kynurenine, indoxyl sulfate, p-cresyl sulfate, asymmetric dimethyl arginine, and uric acid, produced via different metabolic pathways, were higher among people in the increasing creatinine subgroup compared to the stable creatinine subgroup. Cresyl sulfate has been reported to be higher among people with BM+AD compared to controls. The amino acids tryptophan and tyrosine were lower among people in the increasing creatinine subgroup and also reported to be lower among those with BM+AD.

An association between impaired kidney function and AD biomarker levels in plasma was previously observed^13–15,38–43^. Among 6,256 adults no link was observed between impaired kidney function, based on eGFR, at baseline and all-cause or vascular dementia within 17 years, but a cross-sectional analysis in 766 individuals, found an association between impaired kidney function and P-tau181 and NfL^13^. Among 20,618 patients with vascular dementia there was a higher risk of chronic kidney disease progression, but this relationship was not observed in people with other forms of dementia, implicating vascular mechanisms in the brain-kidney axis^12^. Among 7,839 older adults followed for up to 7 years from another report, low baseline eGFR levels were not associated with an increased risk of incident dementia but decline in eGFR levels was associated with an increased risk of AD with a vascular component^44^. In an investigation of cognitive impairment among 561 men, low eGFR was associated with poor cognitive performance, suggesting a role for kidney function in early detection and prevention of cognitive decline^45^. In a different cohort, we previously found positive associations between creatinine levels and AD biomarkers, P-tau181, P-tau231, and P-tau217^21^. In the present analysis, we did not see an increased risk of other dementias among those with increasing creatinine levels; however, we found an increased risk of BM+AD among those with increasing creatinine levels.

Other groups previously examined brain structural and pathological features as potential explanations of these observed associations. Among 1,354 individuals with impaired kidney function at baseline, followed for an average of 5 years, there was an increased risk of AD (HR, 1.44, 95% CI, 1.10 – 1.88) compared to those with normal kidney function. In a subset 453 people with postmortem neuropathological assessment, impaired kidney function was associated with a higher burden of cerebral amyloid angiopathy^46^. Among 191,970 individuals in the UK Biobank, impaired kidney function was associated with an increased risk of dementia and among 12,637 participants with MRI brain scans, severely impaired kidney function was related to lower gray matter volume^17^. We saw that creatinine levels were associated with increased presence of cerebral microbleeds but belonging to a trajectory-based subgroup was not associated with any of the MRI measurements. These results suggest a possible association between impaired kidney function and brain cerebrovascular changes, although the exact causal mechanism and direction is unclear. The observed association may be an indication of poor vascular health, poor clearance of amyloid plaques due to poor renal clearance, or increased creatinine due to decreased fluid intake among those with AD and prevalent microbleeds.

The accumulation of uremic toxins in the periphery due to poor kidney function may be a mechanism underlying the observed association between creatinine and increased risk of AD relevant neuropathology. ^47^. Uremic toxins damage the blood brain barrier, cause vascular injury, neurotoxicity, oxidative stress and cognitive impairment^48^. Indoxyl sulfate is associated with poor cognitive function^49,50^ as well as dementia^51^ and kynurenine is associated with AD biomarkers^52^ and dementia^51^. In mice, ADMA exacerbated brain microvascular pathology^53^ and there are higher levels of ADMA in AD compared to controls ^54,55^. ADMA is an endogenous inhibitor of nitric oxide synthase, and a study reported a negative correlation between ADMA and nitric oxide measured in plasma^54^. Inhibition of nitric oxide synthesis could lead to impaired cerebral blood flow. Muscle mass and diet affect creatinine levels, but muscle mass usually declines with age. An increasing creatinine trajectory is therefore more likely to reflect declining renal clearance. Creatinine itself has little known toxicity, it is more likely a marker of the build-up of other uremic solutes. The lower creatine in the IC subgroup fits the same picture, because the first step of creatine synthesis happens in the kidney. Lower levels of glycerophospholipids have been previously reported in BM+AD (defined by P-tau181 and P-tau217)^21^ compared to controls. Sphingolipids are key components of neuronal membranes and myelin, and their dysregulation in AD has been linked to amyloid-β production, neuroinflammation and blood brain barrier dysfunction. Blood sphingolipids are associated with AD risk and progression, and sphingolipid metabolism is also disrupted in chronic kidney disease. Several other metabolites that have previously been associated with AD were also associated with creatinine trajectory subgroups including: carnitines, sphingolipids, gluconate, tryptophan, and phenylalanine^51,56,57^. Vitamin E, TCA cycle, purine, and amino acid metabolic pathways have been previously associated with AD as well^58–61^. These results offer some biochemical pathways through which impaired kidney function may be linked to an increased risk of AD.

Similar to our results, eGFR has been shown to improve prediction of amyloid positivity^39,62^. We saw that P-tau181 had a higher AUC in differentiating PET/autopsy confirmed AD among people in the IC subgroup compared to those in the SC group. Further, we found that all patients with PET/autopsy confirmed AD in the increasing creatinine group were classified with plasma biomarker positivity while among those in the SC group, not everyone with PET/autopsy confirmed AD had plasma biomarker positivity. These results suggest that accounting or adjusting for creatinine levels might improve disease classification, and trends for increasing creatinine over time might also confound predictive performance of P-tau181.

## Strengths and Limitations

Our study has several strengths. We leveraged longitudinal data available in a large, multi-ethnic community-based cohort study to probe possible mechanisms behind the observed association between declining kidney function, and an increased risk of AD. To the best of our knowledge, this is the first study to investigate the risk of BM+AD among those with an increasing creatinine trajectory. Additionally, all clinical diagnoses were consensus based, and biomarker and metabolomics data was available in all individuals at three time points. Despite these strengths, we note some limitations. We had few participants with clinical AD and other dementia types and may have been underpowered to find small effect sizes. We were unable to calculate eGFR since creatinine levels were not measured using standard clinical methods; however, the strong correlation between standard measurements and the mass spectrometry measurements suggest the results are clinically relevant. There were a limited number of people with PET/autopsy confirmed AD which tempers our ability to draw strong conclusions about those results. Additionally, it is possible, as some previous studies found, that creatinine levels might increase P-tau181 levels unrelated to AD pathology. Longitudinal data spanning over more time would be needed to resolve this relationship.

The findings of this cohort study suggest that in community-dwelling older adults, decline in kidney function, as determined here as increasing plasma creatinine levels over time, is associated with an increased the risk of BM+AD. This increased risk may be due to increased levels of biomarkers due to impaired kidney filtration, or due to circulating uremic toxins, or due to the presence of co-morbidities that may increase the risk of cerebrovascular events. While levels of creatinine did not improve the performance of disease classification models, our results suggest that longitudinal change in creatinine may be relevant to AD blood biomarker studies.

## Data availability

Data are available by submitting a data request form or by reasonable request from corresponding author.

## Data Availability

All data produced in the present study are available upon reasonable request to the authors.

