## Supplemental figures for "A Longitudinal Analysis: Rising Creatinine Levels and Alzheimer’s Disease and its Biomarkers"

**Supplementary figures**

**Figure S1.** The outliers identified in the metabolomics data from the HILIC+ (A) and C18- (B) columns. Batch effects were appropriately adjusted in the data.

**Figure S2.** Correlations between metabolic features identified as creatinine and standardized creatinine levels (mg/dL, last column) measured in a subset of the participants (n = 256). Creatinine measured on the HILIC column had the strongest correlation with standardized creatinine and was used for population stratification using latent class mixed models.

**Figure S3.** In a subset of participants with both P-tau217 and P-tau181 data available (n = 582 at one time point), P-tau217 was strongly correlated with P-tau181 (r = 0.71, p < 2.6e-14) and was positively associated with creatinine (β = 0.38, 95% CI, 0.19 - 0.57), similar to the association between P-tau181 and creatinine (β = 0.35, 95% CI, 0.17 - 0.52).

**Figure S4.** The relationship between creatinine subgroup membership and MRI measures showed higher risk of microbleeds/ silent brain infarcts in the increasing creatinine group compared to the stable creatinine group (A). Relationship between creatinine levels and MRI measures (B).

**Figure S5.** The relationship between creatinine subgroup membership and medication history, stratified by time point. Those in the increasing creatinine subgroup were at higher risk of being on drugs that act on the cardiovascular system and thyroid supplements.

**Figure S6.** Receiver operator curves show predictive power of biomarkers and creatinine. We tested the power of the biomarkers and creatinine to predict PET/autopsy confirmed AD in a subset of the participants with all data available (n = 20). We constructed principal components (PC) of the biomarkers (P-tau181, GFAP, NfL, Ab42/Ab40 ratio, and creatinine) and tested the predictive power of the first three PCs (explained ~ 80% of variance in data, A). The loadings of the biomarkers on each of the three PCs is shown in B. We tested the predictive power of the variables in a few combinations: 1) a base model with age, sex, and race/ethnicity included as predictors, 2) base model with P-tau181, 3) base model with creatinine, and 4) base model with biomarkers PC1, PC2, and PC3. The ROC curves are presented in C and the estimated r-squared and area under the curve for each of the combinations in D. The estimated r-squared and area under the curve for the base model and base model with P-tau181 among those in the increasing creatinine subgroup are shown in E.

**Figure S7.** Sensitivity analysis conducted by restricting the participants to only those in the top 90 percentile of posterior probability of belonging to a creatinine subgroup showed results similar to the main analysis. Estimated hazard ratio showed a greater risk of biomarker + AD (AHR: 2.66, 95% CI: 1.36 – 5.21, A) among those in the increasing creatinine subgroup while there was no difference in risk of other dementia between the two subgroups (AHR: 1.15, 95% CI: 0.12 – 11.36, B).

**Figure S8.** Latent class mixed model analysis was performed to identify 3 (A) and 4 (B) subpopulations. In the model with three subpopulations, two subpopulations with increasing creatinine were identified, one showing a steeper increase (cluster 2), and one with stable creatinine levels. The model with 4 subpopulations showed two subpopulations with increasing levels, one with stable levels, and another with declining levels of creatinine.

**Figure S9.** Sensitivity analysis conducted by using the classifications obtained from the 3-subgroup model showed results similar to the main analysis. Estimated hazard ratio showed higher risk of biomarker + AD (AHR: 1.51, 95% CI: 0.89 – 2.55, A) in the increasing creatinine subgroup and no difference in risk of other dementia among the two subgroups (AHR: 2.42, 95% CI: 0.33 – 17.79, B).

Supplementary Figure S1

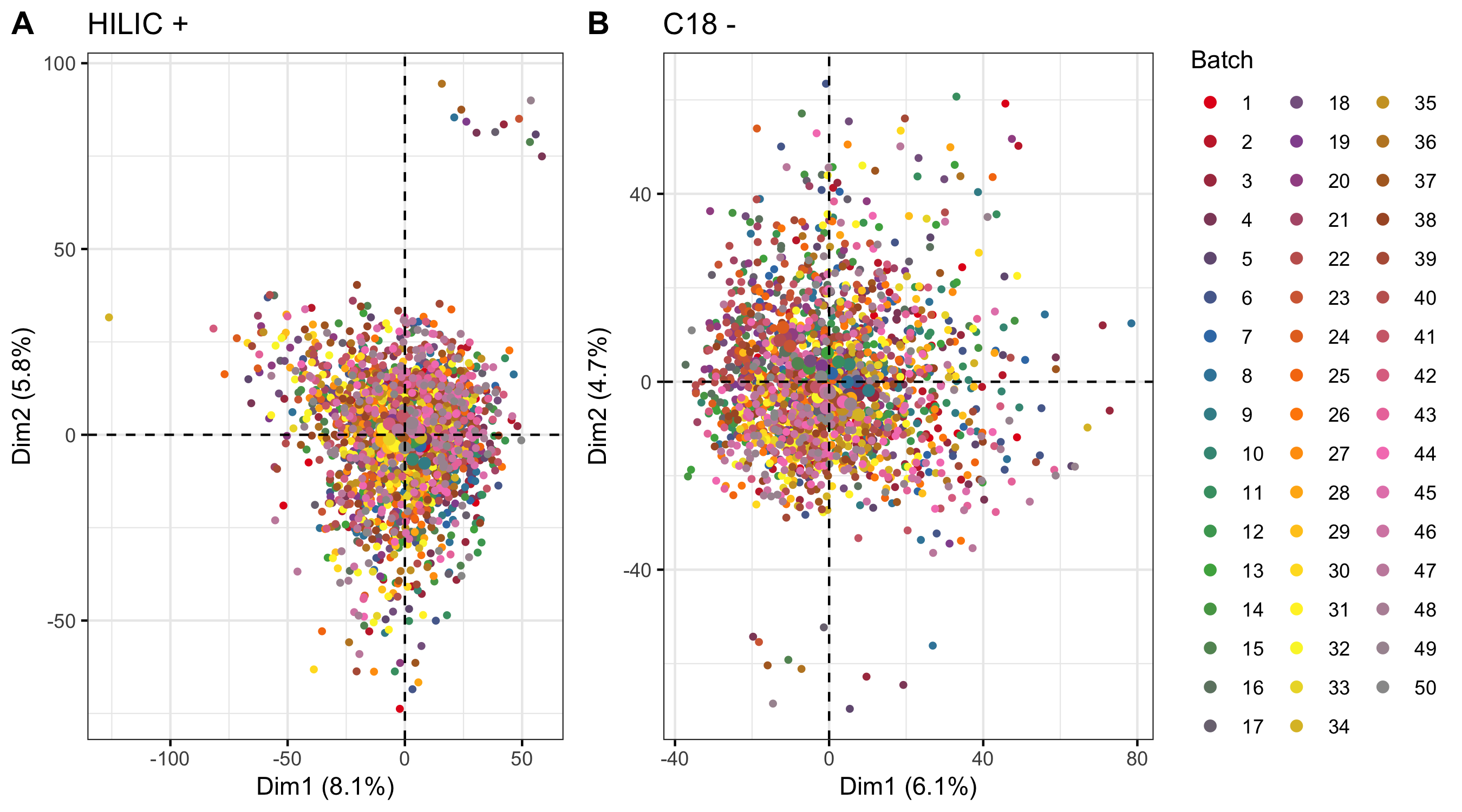

Supplementary Figure S2

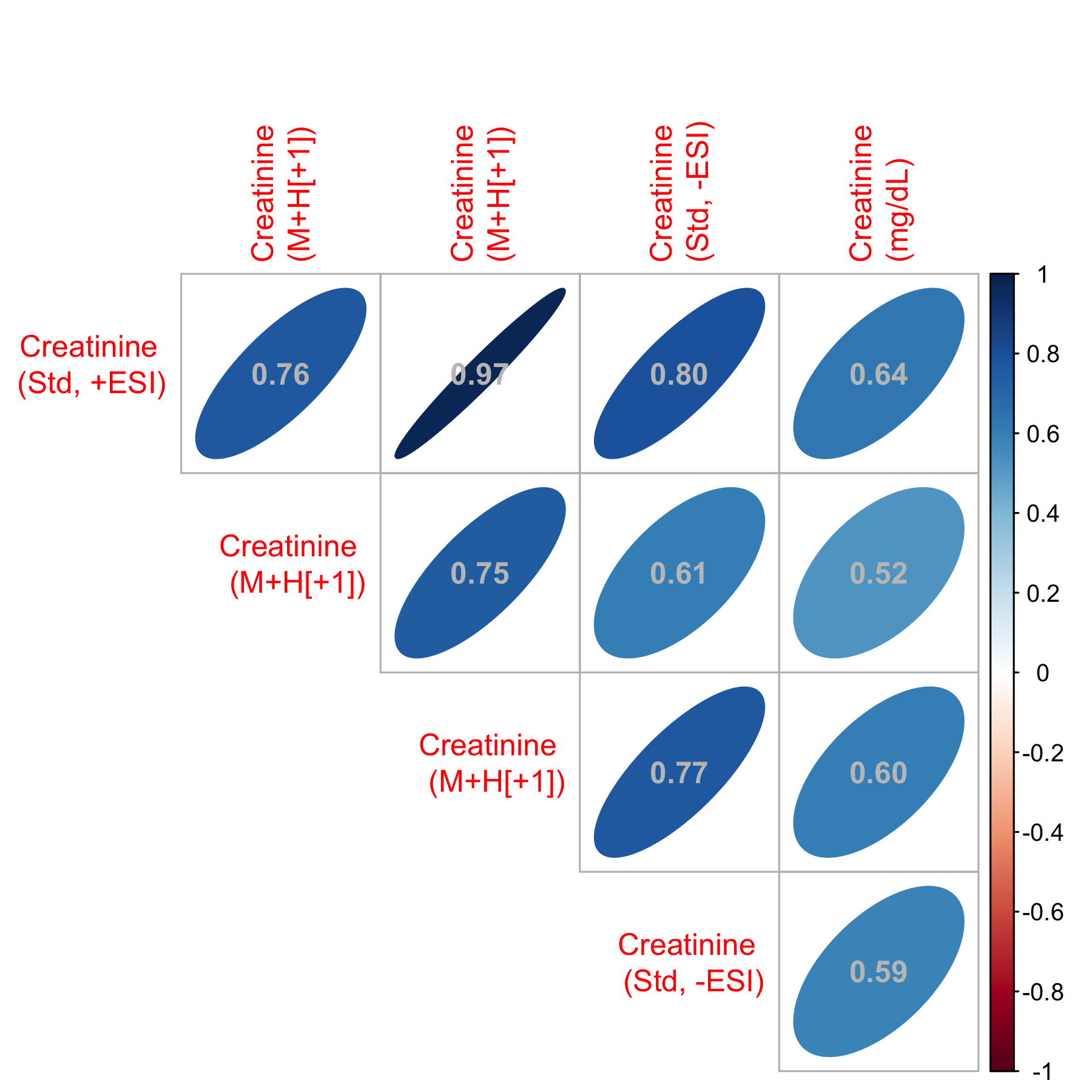

Supplementary Figure S3

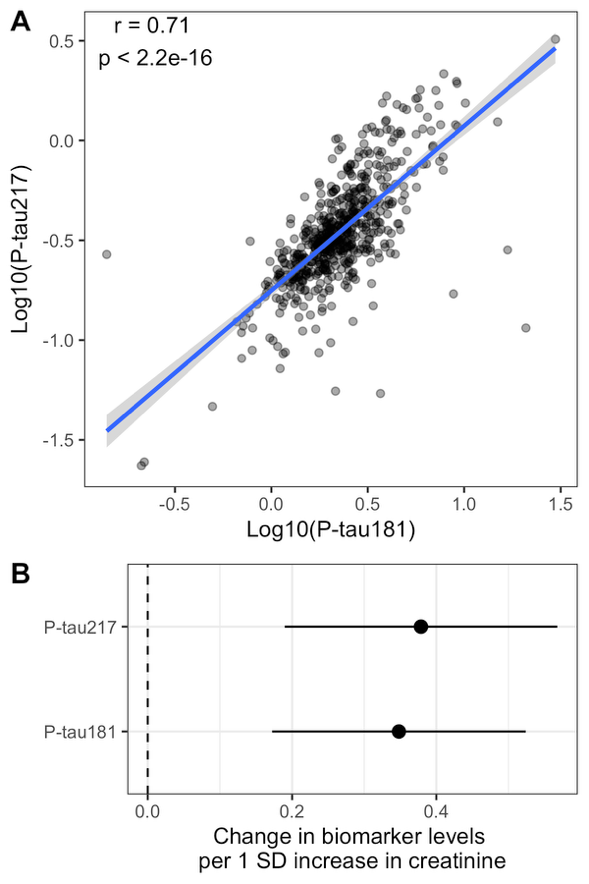

Supplementary Figure S4

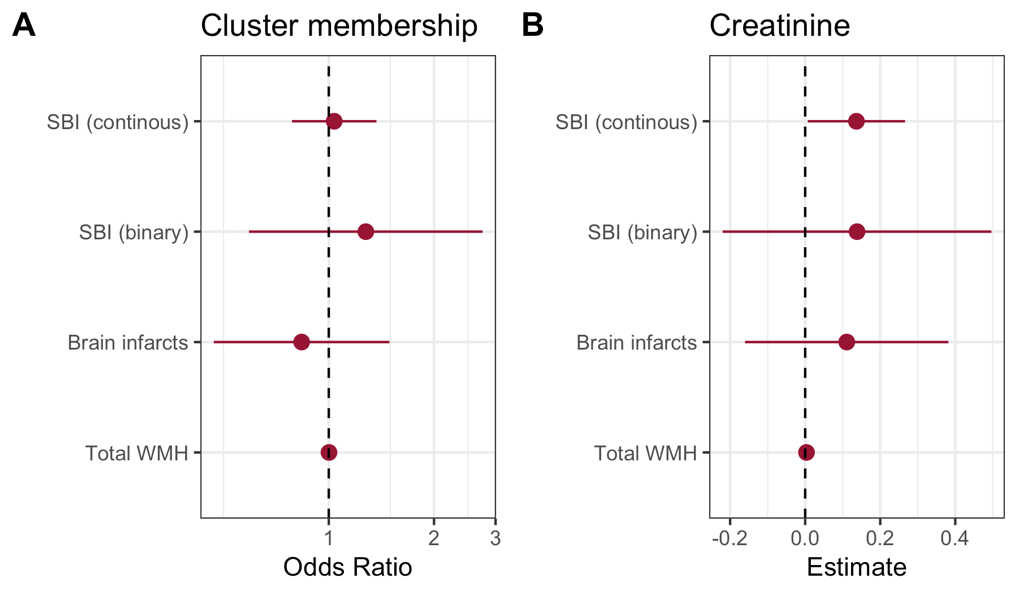

Supplementary Figure S5

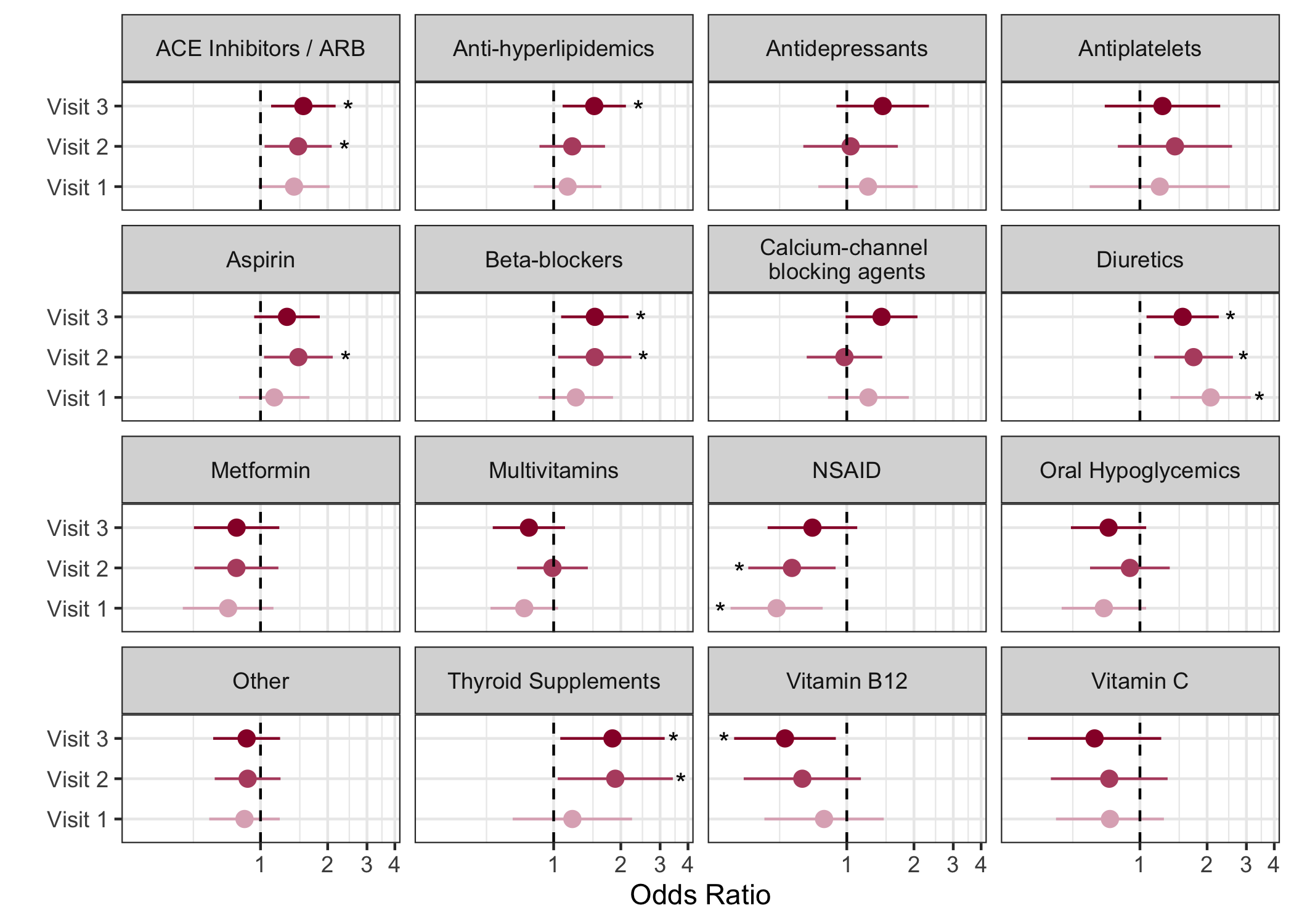

Supplementary Figure S6

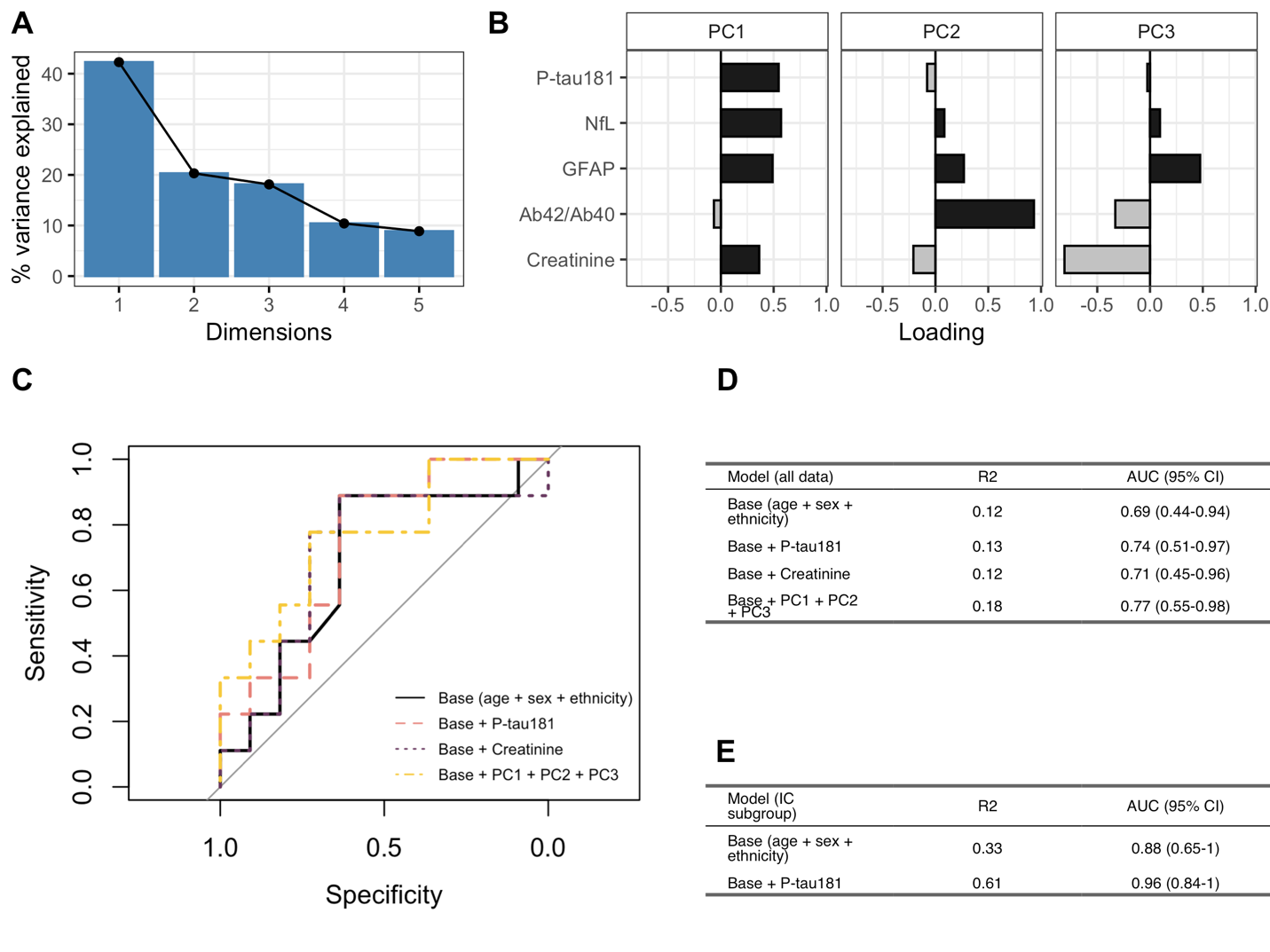

Supplementary Figure S7

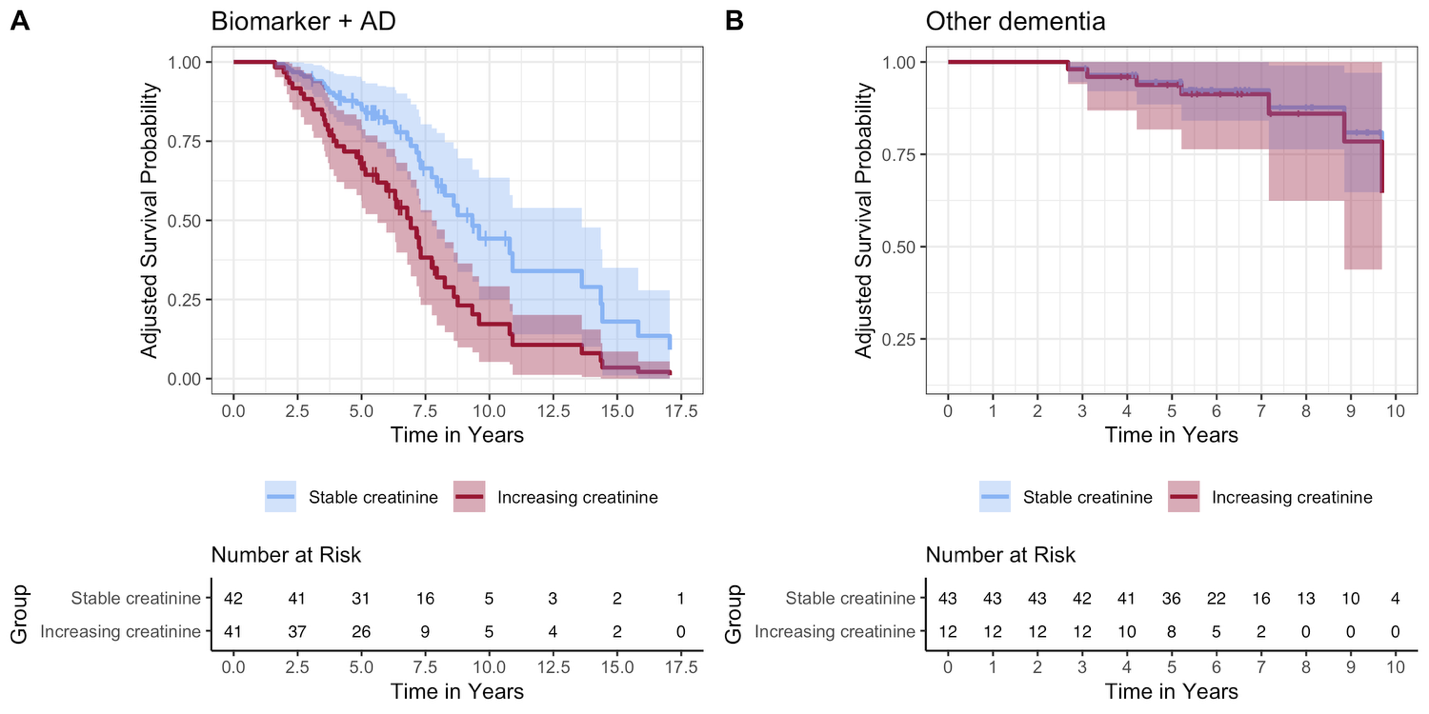

Supplementary Figure S8

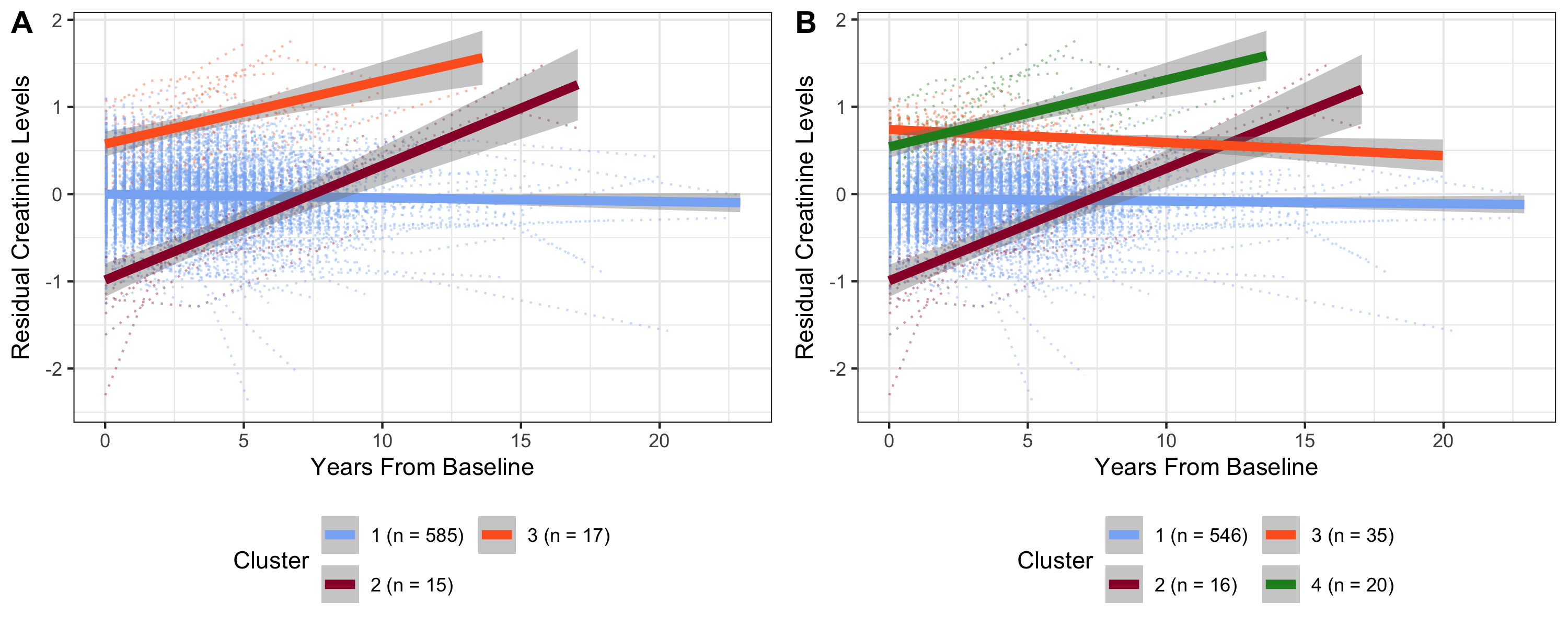

Supplementary Figure S8

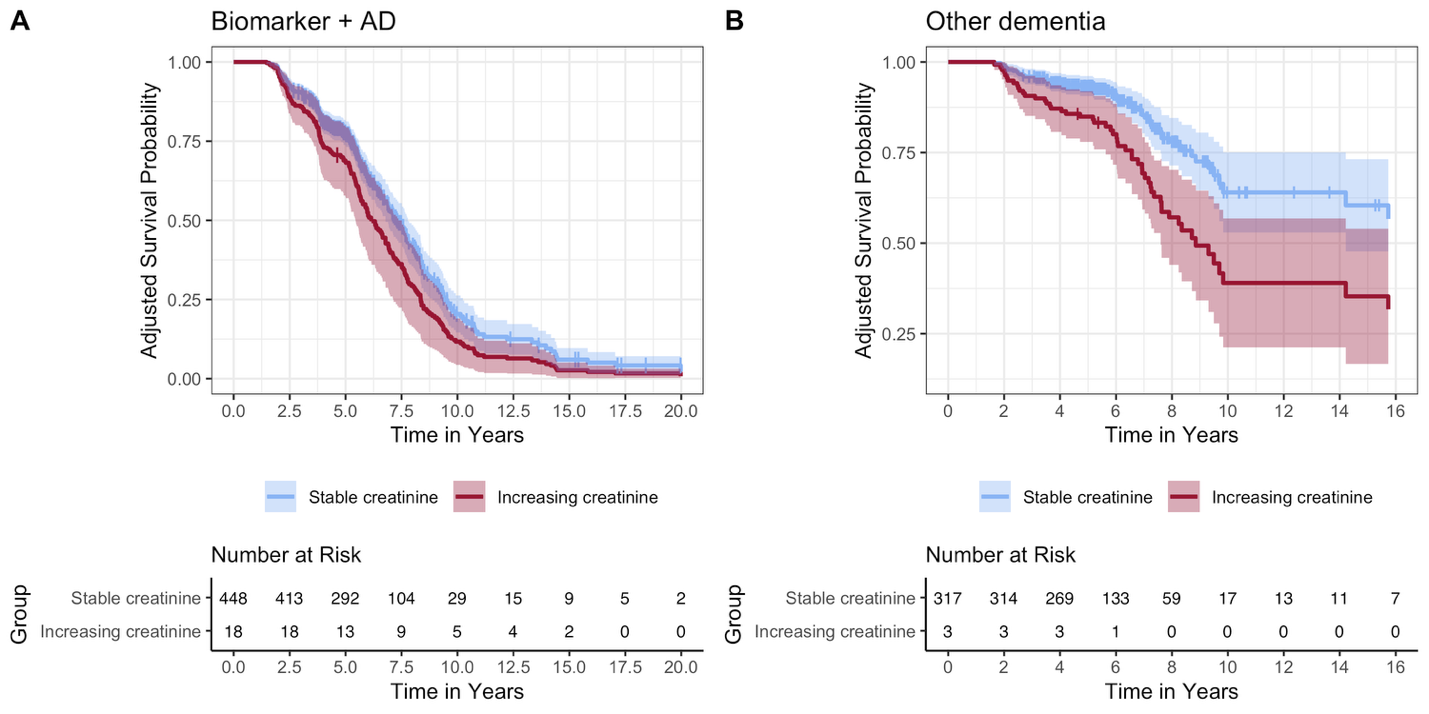
