## Supplemental methods for "A Longitudinal Analysis: Rising Creatinine Levels and Alzheimer’s Disease and its Biomarkers"

Supplementary materials

Methods

**Plasma biomarkers.** blood samples were obtained through standard venipuncture using dipotassium ethylenediaminetetraacetic acid tubes. Plasma was isolated via centrifugation at 2000 × g for 15 minutes at 4°C within 2 hours of collection and aliquoted into polypropylene tubes, frozen, and stored at −80°C. Plasma. The functional lower limits of quantification for these analytes were 2.7 for Aβ40, 0.6 for Aβ42, 0.3 for t-tau, 0.3 for p-tau181, 0.8 for NfL, and 16.6 for GFAP, all measured in pg/mL. Mean coefficients of variation (CV%) were ≤ 5%. Ratios of Aβ42/Aβ40 and p-tau181/Aβ42 were also computed.

**Metabolomics data.** Samples were randomized to ensure equal representation of cases/controls and male/female across the batches while ensuring all sample from the same individual were run in the same batch. This was performed using a randomization algorithm. For each sample, triplicate injections were performed sequentially for each sample, alternating between the HILIC and C18 column. This produced three technical replicates per sample per column.

**Metabolite annotations.** XMSannotator uses a multistage clustering algorithm that uses metabolic pathway associations, intensity profiles, retention time, mass defect, and isotope/adduct patterns to assign putative annotations to metabolic features. When a feature had multiple matches, we used the following rules to assign an annotation: first, we screened features based on the confidence score assigned by xMSannotator, and the annotation with the highest score was used. Second, if all annotations had the same score, we chose the annotation with the lowest difference in expected and observed mass (delta parts per million (ppm)). Finally, if all features had the same score and delta ppm, we indicated the identity as “multiple matches” since we couldn’t decipher a unique putative annotation. If a feature did not match any database entries, it was denoted as “unknown” (36% from HILIC + column and 37% from C18 – column). On the Schymanski scale, level 1 corresponds to a confirmed structure identified through MS/MS and/or comparison to an authentic standard; level 2 to a probable structure identified through spectral matches to a database; level 3 to a putative identification with a speculative structure; level 4 to an unequivocal molecular formula but with insufficient evidence to propose a structure; and level 5 to an exact mass but not enough information to assign a formula.

**Construction of creatinine trajectories.** While the model with 3 or 4 latent variables had lower Bayesian information criteria scores, they captured extreme observations within the population (Supplementary Figure S3). The model with 2 subgroups offered the best distribution of the data, with 321 participants in one and 296 in the other.

R packages and versions used for analysis

| Package | Version |
| --- | --- |
| xMSannotator | 1.3.2 |
| MetaboAnalystR | 4.0.0 |
| lcmm | 2.1.0 |
| Lme4 | 1.1.36 |
| Survival | 3.8.3 |
| adjustedCurves | 0.11.2.9000 |
| gee | 4.13.29 |
| pROC | 1.18.5 |
| pscl | 1.5.9 |
